# malariafwd: a genetically explicit forward simulator of *Plasmodium vivax* transmission with known parasite genealogies

**DOI:** 10.64898/2026.12.09.26370038

**Authors:** Shazia Ruybal-Pesántez

## Abstract

**Summary:** `malariafwd` is an R package for forward simulation of *Plasmodium vivax* transmission and genome-wide parasite ancestry, linking meiotic recombination in mosquitoes with the accumulation and reactivation of genetically explicit hypnozoite lineages in humans. By recording the origin and genealogy of each parasite, `malariafwd` enables users to examine infection histories, trace parasite genealogies and generate marker genotypes to investigate how dormancy and transmission shape infection burden and parasite relatedness, or to evaluate genomic surveillance methods under known simulated conditions.

**Availability and Implementation:** `malariafwd` is an open-source R package distributed under the MIT license. Simulations run in SLiM (≥5.2) through an R interface and the package uses tskit for tree-sequence analysis. Version 0.1.0 is archived on Zenodo (https://doi.org/10.5281/zenodo.24712058). Full documentation and vignettes are available on the package website at https://shaziaruybal.github.io/malariafwd, and the source code is maintained on GitHub (https://github.com/shaziaruybal/malariafwd). All data presented were generated through simulation and are available through the archived release on Zenodo.

**Supplementary information:** Supplementary Notes S1–S3, Tables S1–S3, Figures S1–S6, and reproducibility scripts are available on GitHub (https://github.com/shaziaruybal/malariafwd-appnote).

**Key Messages:**

- `malariafwd` is an open-source R package that simulates *Plasmodium vivax* transmission and whole-genome parasite ancestry in a single forward process, including mosquito-stage meiotic recombination, co-transmission, and a genetically explicit hypnozoite reservoir.
- The origin of every blood-stage clone (e.g. reinfection, relapse, recrudescence or importation) and the full parasite genealogy is recorded compactly as a tree-sequence, so genome-wide relatedness between any pair of parasite genomes can be computed exactly within the simulated genealogy.
- Core dormancy and recombination processes are verified against analytical expectations. A representative three-year simulation runs in a median of seven seconds on a laptop, with genome-wide identity-by-descent computed across approximately 1.2 million genome pairs in a further 0.7 seconds.
- The truth-labelled outputs can support benchmarking of genetic classification methods, population genetic studies under dormancy, study design, and simulation-based inference.

## Introduction

*Plasmodium vivax* is the most geographically widespread malaria parasite and particularly challenging to eliminate. *P. vivax* can persist in humans as dormant liver-stage parasites (hypnozoites) that accumulate across repeated mosquito bites and can reactivate weeks to months later. Dormancy changes how both epidemiological and genetic observations of *P. vivax* are interpreted. For instance, a blood-stage clone detected today may derive from an inoculation months earlier, so the rate at which clones appear in blood reflects both new mosquito-borne infections and hypnozoite activation from the liver reservoir. The genetic relationship between a relapsing parasite and parasites sampled during earlier infections therefore depends on the composition and history of the underlying hypnozoite reservoir. However, genetic signatures of relapses are still poorly understood.

Existing mechanistic models of *P. vivax* transmission have quantified the contribution of the hypnozoite reservoir to infection burden and evaluated the impact of treatment and other interventions (e.g. White et al., 2014, 2018; Mehra et al., 2024; Ciavarella et al., 2025). However, they represent hypnozoites as genetically identical units and do not track the genome-wide ancestry and diversity of individual hypnozoite lineages accumulated across repeated exposure (Anwar et al., 2024), leaving them unable to generate the ground-truth relatedness structure required to benchmark classification methods and better understand genetic signatures of relapses. Generating ground truth therefore requires simulating transmission and genome evolution within a single process, so origin labels come from the event history and relatedness comes from the recorded genealogy.

Forward-time simulation with tree-sequence recording has made genome-scale simulation with exact recorded ancestry computationally tractable across evolutionary biology, human genetics, and conservation ecology, among other fields (Kelleher et al., 2018; Haller et al., 2019, 2026). It has recently been coupled to epidemiological dynamics in e3SIM, which simulates transmission, within-host replication and molecular evolution jointly, but e3SIM does not model recombination and assumes a single pathogen bottleneck at transmission, making it inapplicable to malaria parasites (Xu et al., 2026). Existing malaria-specific genomic epidemiological simulators are restricted to *P. falciparum*, which lacks a latent liver stage, and differ in the extent to which they explicitly represent recombination and genome-wide ancestry (Watson et al., 2021; Hendry et al., 2021; Guo et al., 2024; Wong et al., 2025; Suarez-Salazar et al., 2026). Dormancy also poses a challenge for population genetic simulation because hypnozoites exit the transmitting population without undergoing further mutation and re-enter months later, which may create a seed bank effect (Schneider and Salas, 2022). Coalescent models that allow multiple mergers have recently been shown to describe genomic variation in *P. falciparum* (Goldberg, 2026) and may recover the genealogy. However, these backward-in-time approaches do not generate the infection histories from which ground-truth origin labels arise.

To address these key gaps, I developed `malariafwd`, an R package implementing a forward-time, individual-based model of *P. vivax* transmission that couples host and vector dynamics, co-transmission, meiotic recombination in the mosquito, and a hypnozoite reservoir, with whole-genome simulation and full parasite genealogies (Figure 1). Users can examine infection histories and genome-wide relatedness in the same simulated population under user-specified parameters.

**Figure 1.**
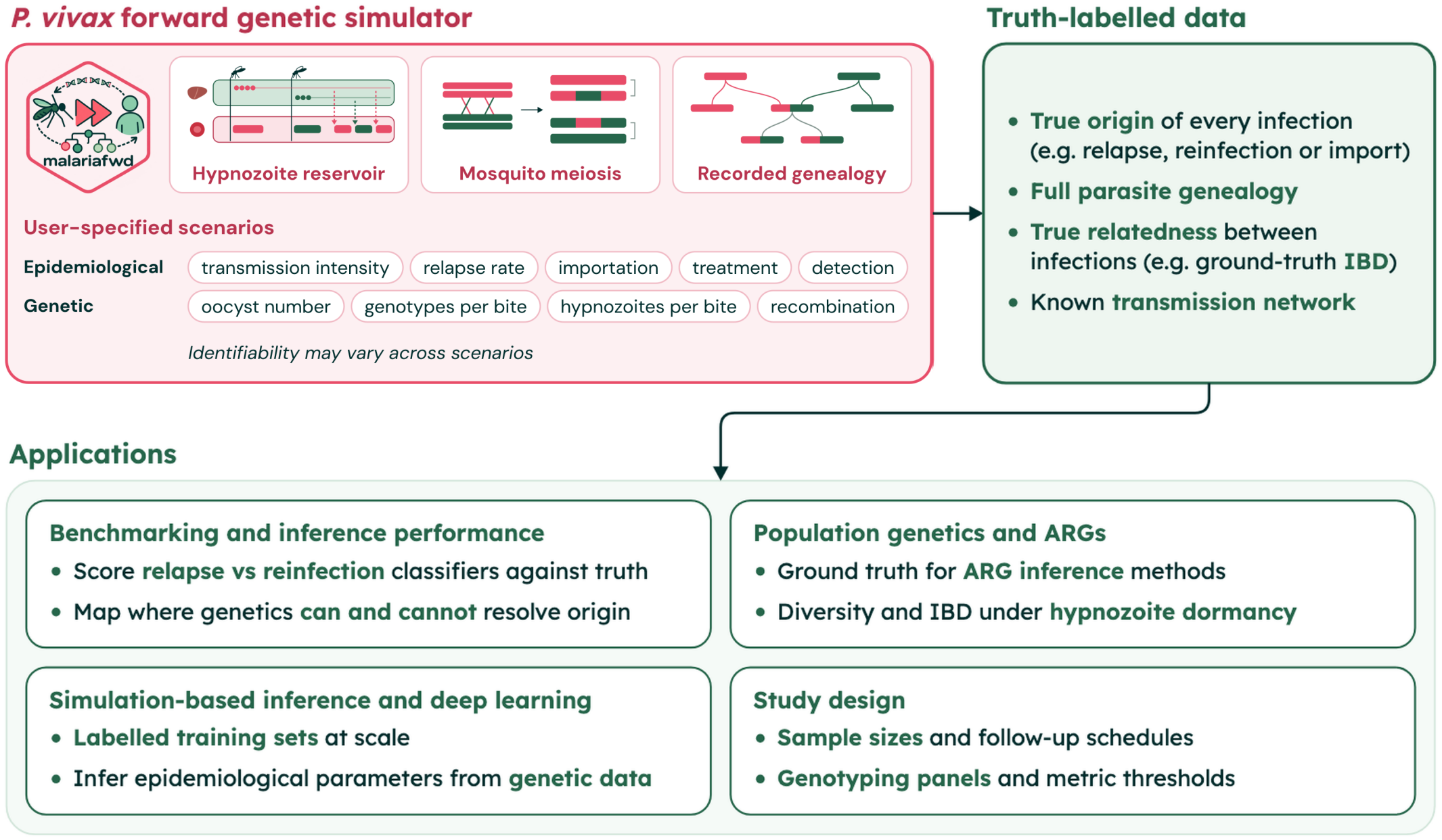
Overview of the `malariafwd` simulation framework and its applications. User-specified epidemiological and genetic scenarios determine the transmission dynamics, accumulation and activation of hypnozoites, and meiotic recombination of *Plasmodium vivax* parasites. The simulation records infection origins, parasite genealogies, identity by descent and transmission links. These outputs support benchmarking, population genetic analyses, simulation-based inference and genomic surveillance study design. *IBD: identity-by-descent; ARG: ancestral recombination graph*

### Model description

Human hosts occupy four states defined by the presence of blood-stage parasites and liver-stage hypnozoites, where a host may carry neither, either, or both. Mosquitoes that take up parasites enter an exposed state and become infectious after a fixed extrinsic incubation period (10 days by default). Each mosquito has a daily biting probability that can vary seasonally, and per-human biting rate depends on the mosquito-to-human ratio. Optional processes include importation, blood-stage treatment, and radical cure (blood-stage and liver-stage treatment).

At an infectious blood meal, each oocyst forms from two gametes sampled independently and uniformly from the host’s transmissible gametocyte pool. Selfing and outcrossing therefore emerge dynamically from the host lineage composition. Outcrossed oocysts undergo four-strand meiosis to produce a tetrad whereby each parental allele occurs in two of the four products at each locus. A selfed oocyst yields four identical products. At a subsequent infectious bite, the mosquito can transmit products from one or more oocysts, allowing distinct parasite lineages to enter the same host in a single inoculation (i.e., co-transmission).

The hypnozoite reservoir follows the batch model of White et al. (2014). At each successful inoculation of parasites, the total number of hypnozoites is drawn from a geometric distribution and each hypnozoite is independently assigned with equal probability to one of the genotypes delivered by that bite. Primary blood-stage infection is established independently for each transmitted genotype with a user-specified probability, irrespective of its hypnozoite allocation. A transmitted genotype can therefore establish a primary blood-stage infection, a hypnozoite batch, both, or neither. Once eligible to activate, hypnozoites face competing daily probabilities of activation and death. When one or more hypnozoites from the same clonal batch activate on the same day, they produce one blood-stage clone. Optional latency stages delay batch activation following the temperate extension of White et al. (2014).

The default haploid genome spans the 14 nuclear chromosomes of the PvP01 reference assembly (*∼*24.2 Mb in total, Auburn et al., 2016). Chromosomes assort independently at meiosis. Within chromosomes, the default crossover rate is uniform at 7.4 × 10^−7^ per base pair, based on the mean rate estimated across three *P. falciparum* genetic crosses (Miles et al., 2016). The whole-genome forward simulation is neutral, with mutation set to zero, and tree-sequence recording retains all genomes by default.

A detailed mathematical specification of the model and its default parameter values is provided in Supplementary Note S1 and Supplementary Table S1.

### Model outputs

The event log records when and where parasite lineages arise throughout the simulation including the relevant oocyst (or a flag if it is imported), inoculation or hypnozoite batch. Each newly patent blood-stage clone is assigned an origin: a reinfection (new infectious bite), relapse (hypnozoite activation), imported infection (acquired externally and user-specified), or recrudescence (survival of blood-stage treatment followed by subpatent persistence to patency). Clones becoming patent in the same host on the same day share an episode identifier but may have different origins. An observation model assigns detection status to each inoculation, importation, activation, or recrudescence according to user-specified probabilities. Clones within the same episode can therefore differ in detection status.

For any pair of retained genomes, users can compute genome-wide IBD (i.e. the proportion of the genome shared by descent) and identify the chromosomal segments they share. To generate marker genotypes, users specify biallelic loci and their allele frequencies via `simulate_genotypes()`. The package draws alleles for founder and imported genomes at those loci, then uses the recorded genealogy to determine which allele each descendant inherited. The resulting genotypes can be exported in VCF format `via write_vcf()`. It is worth noting that marker genotypes are not generated by a within-host model. Thus, a host’s sample records which alleles are present, not their proportions, and because the genome carries no mutation, in the current model genomes differ only by descent.

### Implementation and usage

Simulations are configured and validated with `vivax_params()` and executed with `run_sim()`, which returns a `vivax_run` object providing access to the event log, daily host and mosquito state records, tree sequence, and simulation parameters. Completed runs can be reloaded with `load_run()`, and `example_run()` provides a built-in demo output object. For recurrence analysis, `classify_cases()` returns the origin and detection status of each blood-stage genotype onset and `recurrences()` pairs recurrent clones with earlier clones from the same host for linkage to IBD.

### Validation and performance

The model is implemented in Eidos for SLiM (*≥*5.2) and tested across Linux, macOS, and Windows via continuous integration, alongside automated checks on parameter consistency, event histories, and recorded tree-sequence ancestry. Core dormancy and recombination processes are validated against their analytical expectations (Supplementary Table S2, Supplementary Figure S1). In a simulation tracking competing daily probabilities of hypnozoite activation and death, 313 of 448 resolved hypnozoites activated (69.9%, vs. 72.2% expected). Across 85 pairs of meiotic products from 45 outcrossed oocysts formed by unrelated parents, mean shared IBD segment length was 0.48 Mb (vs. 0.49 Mb expected). Ancestry was also preserved across three audited simulation configurations comprising 845 relapses in total (218, 362, and 265, respectively), with every relapsing clone shared an IBD fraction of 1 with its originating hypnozoite.

A representative simulation of 200 humans and 400 mosquitoes over three years illustrates the epidemiological and genetic outputs generated by `malariafwd` (Supplementary Figure S2). On an Apple M5 laptop (10 cores, 32 GB RAM), the simulation completed in a median of 7 seconds (range 6–8 seconds across ten seeds), with peak SLiM memory consumption of 51 MB (33–89 MB), and producing a tree-sequence file of 6 MB (3–11 MB) (Supplementary Table S3). Computing ground-truth IBD across all pairs of infections (a median of 1,560 genomes and 1.2 million pairs per simulation) then takes 0.7 seconds (0.2–2.2 seconds), with a combined peak R and Python memory consumption of 420 MB (340–640 MB). Computational requirements increased with population size, simulation duration and transmission intensity (Supplementary Figures S3–S4). Simulations spanning 50 years remained computationally feasible on a standard laptop. Retaining complete parasite genealogies (default `RETAIN_FULL_HISTORY=TRUE`) increases memory and storage requirements but enables retrospective genetic comparisons across the full simulation history (Supplementary Figure S5). Users can use `recurrences()` to access targeted pair queries for within-host genetic comparisons, which is far cheaper than all-against-all pairwise comparisons. Independent simulations can be parallelised across cores using *future*, such as multi-run parameter sweeps using `run_grid()`.

## Applications and examples

Across ten seeds of the representative scenario, the molecular force of blood-stage infection (molFOB) averaged 3.7 per person-year, of which 1.4 were attributable to new mosquito-borne infections (Supplementary Note S3 and Supplementary Figure S2D). The difference reflects the contribution of relapses from the accumulated hypnozoite reservoir. When primary infections and relapses were detected with probabilities of 0.60 and 0.15, respectively, relapses accounted for a mean of 62% of all clone onsets due to relapse or reinfection (range 58–67%), but only 28% of detected onsets (range 25–35%, Supplementary Figure S6A). Consequently, under this incomplete detection, reinfections dominated detected cases despite relapses accounting for most underlying acquisitions.

A second source of discrepancy arises when a hypnozoite activates while a blood-stage clone of the same lineage is already patent in the host. These masked relapses are recorded in the event history but introduce no additional lineage detectable by genotyping. In a five-year calibration scenario of 400 humans and 800 mosquitoes, with a mean of three hypnozoites established per infectious bite, relapses accounted for 63% of all blood-stage clone acquisitions over the final three years, averaged across three seeds. Excluding masked relapses from both the relapse numerator and total acquisition denominator count reduced this estimate to 37% (Supplementary Figure S6B). Thus, the contribution of relapses to infection burden depends on how acquisitions are defined, even when the underlying infection histories are identical.

Linking these event histories to the recorded genealogy distinguishes true origin from genetic identifiability: a relapsing clone is identical by descent to its originating hypnozoite, yet its relatedness to parasites sampled at an earlier visit depends on which lineages were previously patent and their shared ancestry. For instance, distinct meiotic products from an outcrossed oocyst share IBD tracts shaped by recombination (Supplementary Figure S2E). Relapses can also systematically bias methods that equate recent common ancestry with recent transmission.

The truth-labelled outputs from `malariafwd` support four broader research applications (Figure 1). First, they enable rigorous benchmarking of recurrence classification methods such as Pv3Rs (Foo et al., 2026) and *P. vivax* molecular correction approaches (Taylor et al., 2026) under realistic transmission and model misspecification. Because within-host relatedness across successive episodes emerges directly from the forward process, models can also be evaluated against epidemiological and genetic summaries jointly. Second, `malariafwd` provides a mechanistic generative model for population genetics and ancestral recombination graphs under dormancy. Because a hypnozoite reservoir can act as a genetic seed bank, standard population genetic expectations may be miscalibrated for *P. vivax* (Schneider and Salas, 2022) and whether dormancy attenuates the genetic signatures of declining transmission can be investigated explicitly. Third, the package can generate large-scale labelled synthetic datasets for simulation-based inference and deep learning approaches, for example to infer underlying transmission metrics such as the molecular force of blood-stage infection (molFOB) and force of infection (FOI) from sparse surveillance data and intractable likelihoods. Finally, simulations can inform study design, for instance, by comparing sample sizes, follow-up schedules, genotyping panels, and relatedness thresholds under a specified transmission setting.

## Limitations

Several simplifying assumptions should be considered when interpreting outputs from `malariafwd` v0.1.0. Primary blood-stage infections begin on the day of inoculation and hosts experience homogeneous biting without acquired immunity or within-host density dependence. There is no post-treatment prophylaxis so hosts can be reinfected or relapse immediately after treatment. There is no age structure or demographic characteristics in the host population. The simulated genome is neutral, and founder and imported genomes are assigned alleles independently from user-specified frequencies, without background linkage disequilibrium or relatedness. This limits the realism of genotype data in its current output form. Host-level genotypes record allele presence without modelling within-sample allele frequencies or sequencing depth. Priorities for ongoing development include adding a pre-patent liver delay, host immunity, post-treatment prophylaxis, and more realistic ancestral genomic variation through recapitation with neutral mutations.

## Conclusions

`malariafwd` integrates population genetics with epidemiological models of *P. vivax* transmission. By simulating transmission and whole-genome ancestry within a single forward process, `malariafwd` produces truth-labelled infection histories alongside mechanistic quantities that cannot be observed empirically, including the genotypes and genealogies of latent hypnozoites. It is designed for method developers benchmarking inference tools or training simulation-based models, population geneticists studying non-Kingman dynamics under dormancy, and malaria modellers and genomic epidemiologists integrating genetically explicit dynamics to better understand *P. vivax* transmission and infection.

## Data Availability

malariafwd is an open-source R package distributed under the MIT license. Simulations run in SLiM (≥5.2) through an R interface and the package uses tskit for tree-sequence analysis. Version 0.1.0 is archived on Zenodo (https://doi.org/10.5281/zenodo.24712058). Full documentation and vignettes are available on the package website at https://shaziaruybal.github.io/malariafwd, and the source code is maintained on GitHub (https://github.com/shaziaruybal/malariafwd). All data presented were generated through simulation and are available through the archived release on Zenodo. Supplementary Notes S1-S3, Tables S1-S3, Figures S1-S6, and reproducibility scripts are available on GitHub (https://github.com/shaziaruybal/malariafwd-appnote).

## Acknowledgments

Sincere thanks to Ben Haller, Bob Verity, Aimee Taylor, Sarah Auburn, Ric Price, Rob Commons, Kamala Thriemer, and Ivo Mueller for useful feedback and discussions at various stages of model development. During the preparation of this work the author used Claude Code to aid in code writing and efficient structuring of the R package and GitHub repository. The first iterations of the SLiM model and basic package functions were written by the author without AI assistance. All code written with the help of Claude was checked and validated by the author and the author takes full responsibility for the software.

## References

M. N. Anwar, L. Smith, A. Devine, S. Mehra, C. R. Walker, E. Ivory, E. Conway, I. Mueller, J. M. McCaw, J. A. Flegg, and R. I. Hickson. Mathematical models of Plasmodium vivax transmission: A scoping review. PLoS Computational Biology, 20(3):e1011931, 2024. doi: 10.1371/journal.pcbi.1011931.

S. Auburn, U. Böhme, S. Steinbiss, H. Trimarsanto, J. Hostetler, M. Sanders, Q. Gao, F. Nosten, C. I. Newbold, M. Berriman, R. N. Price, and T. D. Otto. A new Plasmodium vivax reference sequence with improved assembly of the subtelomeres reveals an abundance of pir genes. Wellcome Open Research, 1:4, 2016. doi: 10.12688/wellcomeopenres.9876.1.

C. Ciavarella, C. Drakeley, R. N. Price, I. Mueller, and M. White. Quantifying Plasmodium vivax radical cure efficacy: a modelling study integrating clinical trial data and transmission dynamics. The Lancet Infectious Diseases, 25(6):668–677, 2025. doi: 10.1016/S1473-3099(24)00689-3.

Y. S. Foo, M. T. White, and A. R. Taylor. Pv3Rs: Plasmodium vivax relapse, recrudescence, and reinfection statistical genetic inference. Bioinformatics, 42(1):btaf643, 2026. doi: 10.1093/bioinformatics/btaf643.

A. Goldberg. Rare variation in malaria parasites biases population-genetic inference. bioRxiv, 2026. doi: 10.64898/2026.01.09.698000.

B. Guo, V. Borda, R. Laboulaye, M. D. Spring, M. Wojnarski, B. A. Vesely, J. C. Silva, N. C. Waters, T. D. O’Connor, and S. Takala-Harrison. Strong positive selection biases identity-by-descent-based inferences of recent demography and population structure in Plasmodium falciparum. Nature Communications, 15 (1):2499, 2024. doi: 10.1038/s41467-024-46659-0.

B. C. Haller, J. Galloway, J. Kelleher, P. W. Messer, and P. L. Ralph. Tree-sequence recording in SLiM opens new horizons for forward-time simulation of whole genomes. Molecular Ecology Resources, 19 (2):552–566, 2019. doi: 10.1111/1755-0998.12968.

B. C. Haller, P. L. Ralph, and P. W. Messer. SLiM 5: Eco-evolutionary simulations across multiple chromosomes and full genomes. Molecular Biology and Evolution, 43(1):msaf313, 2026. doi: 10.1093/molbev/msaf313.

J. A. Hendry, D. Kwiatkowski, and G. McVean. Elucidating relationships between P.falciparum prevalence and measures of genetic diversity with a combined genetic-epidemiological model of malaria. PLoS Computational Biology, 17(8):e1009287, 2021. doi: 10.1371/journal.pcbi.1009287.

J. Kelleher, K. R. Thornton, J. Ashander, and P. L. Ralph. Efficient pedigree recording for fast population genetics simulation. PLoS Computational Biology, 14(11):e1006581, 2018. doi: 10.1371/journal.pcbi.1006581.

S. Mehra, P. G. Taylor, J. M. McCaw, and J. A. Flegg. A hybrid transmission model for Plasmodium vivax accounting for superinfection, immunity and the hypnozoite reservoir. Journal of Mathematical Biology, 89(1):7, 2024. doi: 10.1007/s00285-024-02088-7.

A. Miles, Z. Iqbal, P. Vauterin, R. Pearson, S. Campino, M. Theron, K. Gould, D. Mead, E. Drury, J. O’Brien, V. Ruano Rubio, B. MacInnis, J. Mwangi, U. Samarakoon, L. Ranford-Cartwright, M. Ferdig, K. Hayton, X.-Z. Su, T. Wellems, et al. Indels, structural variation, and recombination drive genomic diversity in Plasmodium falciparum. Genome Research, 26(9):1288–1299, 2016. doi: 10.1101/gr.203711.115.

K. A. Schneider and C. J. Salas. Evolutionary genetics of malaria. Frontiers in Genetics, 13:1030463, 2022. doi: 10.3389/fgene.2022.1030463.

D. Suarez-Salazar, V. Corredor-Espinel, and M. Santos-Vega. From low to high transmission: diversity-dependent responses of Plasmodium falciparum population structure to transmission intensity. Philosophical Transactions of the Royal Society B: Biological Sciences, 381(1964):20250301, 2026. doi: 10.1098/rstb.2025.0301.

A. R. Taylor, Y. S. Foo, and M. T. White. Revisiting Plasmodium vivax molecular correction. medRxiv, 2026. doi: 10.64898/2026.06.02.26354709.

O. J. Watson, L. C. Okell, J. Hellewell, H. C. Slater, H. J. T. Unwin, I. Omedo, P. Bejon, R. W. Snow, A. M. Noor, K. Rockett, C. Hubbart, J. I. Nankabirwa, B. Greenhouse, H.-H. Chang, A. C. Ghani, and R. Verity. Evaluating the performance of malaria genetics for inferring changes in transmission intensity using transmission modeling. Molecular Biology and Evolution, 38(1): 274–289, 2021. doi: 10.1093/molbev/msaa225.

M. T. White, S. Karl, K. E. Battle, S. I. Hay, I. Mueller, and A. C. Ghani. Modelling the contribution of the hypnozoite reservoir to Plasmodium vivax transmission. eLife, 3:e04692, 2014. doi: 10.7554/eLife.04692.

M. T. White, P. Walker, S. Karl, M. W. Hetzel, T. Freeman, A. Waltmann, M. Laman, L. J. Robinson, A. Ghani, and I. Mueller. Mathematical modelling of the impact of expanding levels of malaria control interventions on Plasmodium vivax. Nature Communications, 9(1):3300, 2018. doi: 10.1038/s41467-018-05860-8.

W. Wong, L. Wang, S. F. Schaffner, X. Li, I. Cheeseman, T. J. C. Anderson, A. Vaughan, M. Ferdig, S. K. Volkman, D. L. Hartl, and D. F. Wirth. MalKinID: A classification model for identifying malaria parasite genealogical relationships using identity-by-descent. Genetics, 229(2):iyae197, 2025. doi: 10.1093/genetics/iyae197.

P. Xu, S. Liang, A. Hahn, V. Zhao, W. T. J. Lo, B. C. Haller, B. Sobkowiak, M. H. Chitwood, C. Colijn, T. Cohen, K. Y. Rhee, P. W. Messer, M. T. Wells, A. G. Clark, and J. Kim. e3SIM: Epidemiological-ecological-evolutionary simulation framework for genomic epidemiology. Methods in Ecology and Evolution, 17(4): 1051–1059, 2026. doi: 10.1111/2041-210x.70278.

