## Supplementary Material for "malariafwd: a genetically explicit forward simulator of *Plasmodium vivax* transmission with known parasite genealogies"

Shazia Ruybal-Pesántez[*]

[*]Contact: shazia.ruybal@isglobal.org

malariafwd version 0.1.0

---

**References** **11**

### Supplementary Note S1. Model specification

#### S1.1 Host and mosquito dynamics

The model follows individual humans, mosquitoes and parasite lineages in daily time steps. A host can carry blood-stage parasites, liver-stage hypnozoites, both or neither. Several clones can coexist in the same host. Founder hosts begin with a blood-stage clone and an empty liver reservoir. All mosquitoes are initially uninfected.

Each mosquito bites at most once per day and selects a host uniformly at random. With baseline biting probability $a$, seasonal amplitude $A$ and peak day $\phi$, the daily biting probability in the absence of interventions is

$$a(t) = \min\{1,\ \max\{0,\ a\,[1 + A\cos(2\pi(t-\phi)/365)]\}\}.$$

For $M$ mosquitoes and $H$ humans, the expected number of bites per host on day $t$ is $Ma(t)/H$. Biting is constant when $A = 0$. Following uptake, parasites become transmissible after a fixed extrinsic incubation period. A mosquito can carry broods acquired on different days. When it dies, a susceptible mosquito replaces it.

#### S1.2 Gamete sampling and recombination

At each successful uptake, the model draws a positive number of oocysts. The default distribution is a zero-truncated Poisson. A zero-truncated negative binomial allows for overdispersion. Each oocyst forms from two independent draws from the host's transmissible gametocyte pool. If lineage $i$ contributes a fraction $q_i$ of this pool, the probability of outcrossing is $1 - \sum_i q_i^2$.

Selfing produces four identical products. In an outcross, four-strand meiosis produces a tetrad in which two products inherit each parental copy at every locus. The 14 nuclear chromosomes of the PvP01 assembly assort independently (Auburn et al., 2016). The default within-chromosome crossover rate is $7.4 \times 10^{-7}$ per base pair per meiosis. The model uses the mean map estimate of 13.5 kb per cM from three *P. falciparum* crosses as a proxy for *P. vivax* (Miles et al., 2016). The forward simulation is neutral and introduces no new mutations. To generate marker data, alleles are drawn at user-specified loci for each founder and imported genome. Descendants inherit these alleles along the recorded genealogy.

#### S1.3 Inoculation and establishment

At each successful infectious bite, the model samples products from broods that have completed incubation. The number of draws follows a zero-truncated Poisson distribution. Products are sampled in proportion to their multiplicity. The model counts repeated draws of the same lineage once. Let $k$ be the number of distinct lineages transmitted.

Following White et al. (2014), the total number of hypnozoites $N$ established by the bite is geometrically distributed on the non-negative integers, with mean $\nu$. Each hypnozoite is then assigned independently and with equal probability to one of the $k$ lineages.

$$\Pr(N = n) = \frac{1}{1+\nu}\left(\frac{\nu}{1+\nu}\right)^n, \qquad n = 0, 1, 2, \ldots$$

$$(H_1, \ldots, H_k) \mid N, k \sim \text{Multinomial}(N,\ 1/k, \ldots, 1/k).$$

Thus, a lineage receives $N/k$ hypnozoites on average conditional on $N$ and $k$, and may receive none. Each positive count $H_i$ forms one clonal batch. Independently of this allocation, each lineage establishes a primary blood-stage clone with probability $p$, so $B_i \sim \text{Bernoulli}(p)$. At the defaults ($\nu = 3$, $p = 1$), one in four successful bites leaves no hypnozoites and all transmitted lineages establish a primary infection. At $\nu = 0$, the reservoir receives no hypnozoites.

#### S1.4 Hypnozoite activation, death and latency

Let $h$ denote the number of eligible hypnozoites in a clonal batch at the start of a day. Each hypnozoite activates with probability $f$, dies with probability $\mu$ or remains in the reservoir. The daily numbers activating ($X$), dying ($D$) and remaining ($U$) follow

$$(X, D, U) \mid h \sim \text{Multinomial}(h,\ f,\ \mu,\ 1 - f - \mu).$$

If $X$ is positive, the batch produces one blood-stage clone that day, irrespective of the number of hypnozoites that activated. Under constant probabilities, the probability that an eligible hypnozoite activates before dying is $f/(f+\mu)$. This probability refers to the fate of an individual hypnozoite. Counting relapse-derived clones instead would combine multiple activations from the same batch on the same day.

In the temperate extension, a batch passes through $m$ latency stages. On each latent day, individual hypnozoites die with probability $\mu$ and the surviving batch advances with probability $\delta$. Activation first becomes possible on the day after completion of the final stage. The default $m = 0$ omits this delay.

#### S1.5 Clearance, treatment and recrudescence

An untreated patent clone clears independently each day after onset with probability $1/d$, where $d$ is the mean duration of blood-stage infection in days. Clearance of one clone can therefore leave others patent in the same host.

When case management is enabled, a detected case can trigger treatment after a geometrically distributed delay. The course acts on the clones that are patent in the host on that day, except any that became patent the same day. Subpatent clones are not affected. A surviving clone may remain patent or become subpatent and subsequently recrudesce. Radical cure accompanies a blood-stage course and acts on the liver reservoir. Its effect can be drawn once for the host or separately for each hypnozoite. Treatment confers no subsequent prophylaxis. The default delay from suppression to recrudescence is geometric with a mean of 10.5 days.

Within a day, the model updates the reservoir, gives the previous day's imports their hypnozoite batches, processes mosquito bites and then records recrudescences. Scheduled case treatment precedes natural clearance. Mosquito replacement, any scheduled mass treatment and importation follow. Daily state records describe the resulting population.

#### S1.6 From infection histories to observed cases

The event history records how each blood-stage clone arose. An episode groups all clones becoming patent in the same host on the same day. Detection is drawn once per bite, importation, activation event or recrudescence. Several clones transmitted together share a detection outcome, whereas two events within one episode can differ in detection status.

Let $B$, $I$ and $R$ count blood-stage clone acquisitions from local bites, imports and relapses during $T$ person-years of follow-up. For $H$ hosts observed over $w$ days, $T = Hw/365$. The acquisition rates reported in the main text are

$$\text{FOI} = \frac{B+I}{T}, \qquad\qquad \text{molFOB} = \frac{B+I+R}{T}.$$

Recrudescence restores patency of an existing clone and is excluded from both rates. A relapse contributes to molFOB even when its lineage has previously been observed. Two comparisons illustrate why the definition of an observed acquisition matters.

**Differential detection.** Among local reinfections and relapses, the relapse fraction is $R/(B+R)$. Restricting the calculation to detected onsets replaces both counts with their detected subsets.

**Masking.** A relapse is masked when a clone of the same lineage was already patent in the host from an earlier day. If $M_r$ of the $R$ relapses are masked, excluding them changes the relapse fraction of all acquisitions from $R/(B+I+R)$ to $(R-M_r)/(B+I+R-M_r)$. Neither example in Supplementary Note S3 includes imports ($I=0$), so both comparisons start from the same fraction, $R/(B+R)$. The recorded genealogy and infection history are unchanged. A masked relapse can still be classified as detected by the observation model.

#### Table S1. Selected model parameters and default values

The table lists selected defaults in malariafwd v0.1.0. The model parameter reference gives the full set of arguments, valid ranges and sources. The settings specific to each example are given in Supplementary Notes S2 and S3.

| Parameter | Meaning and units | Default |
| --- | --- | --- |
| `BITING_RATE` | Bite probability per mosquito per day | 0.10 |
| `P_TRANS_HV` | Probability of uptake from an infectious host | 0.50 |
| `P_TRANS_VH` | Probability of transmission from an infectious mosquito | 0.50 |
| `EIP_DAYS` | Extrinsic incubation period in days | 10 |
| `MOSQ_LIFESPAN` | Mean adult lifespan in days | 10 |
| `LAMBDA_OOCYSTS` | Oocyst count parameter before truncation | 2 |
| `LAMBDA_SPOROZOITES` | Product count parameter before truncation | 2 |
| `RECOMB_RATE` | Within-chromosome crossover rate per bp | $-1$ (map rate) |
| `P_PRIMARY` | Primary establishment per transmitted lineage, $p$ | 1 |
| `NU_HYPNOZOITE_BATCH` | Mean hypnozoite count per successful bite, $\nu$ | 3 |
| `ALPHA_ACTIVATE` | Activation per eligible hypnozoite per day, $f$ | 1/170 |
| `MU_HYPNOZOITE` | Death per hypnozoite per day, $\mu$ | 1/442 |
| `K_LATENCY` | Number of latency stages, $m$ | 0 |
| `DELTA_LATENCY` | Progression per latent batch per day, $\delta$ | 1/100 |
| `MEAN_BLOOD_STAGE_DURATION` | Mean untreated patent duration in days, $d$ | 60 |
| `BLOODCURE_COVERAGE` | Treatment probability given detection | 0 |
| `P_DETECT_PRIMARY` | Detection of a primary infection or import | 1 |
| `P_DETECT_RELAPSE` | Detection of a relapse | 1 |

Any value of `RECOMB_RATE` that is zero or negative, including the default of $-1$, selects the map rate of $7.4 \times 10^{-7}$ per base pair. For the two zero-truncated Poisson counts, a parameter of 2 corresponds to a conditional mean of $2/(1-e^{-2}) \approx 2.31$. Several sampled products can carry the same lineage.

### Supplementary Note S2. Verification against analytical expectations

#### S2.1 Fate of individual hypnozoites

With constant activation and death probabilities, the chance of remaining eligible for another day is $1 - f - \mu$. Summing $f(1 - f - \mu)^t$ over $t \geq 0$ gives $f/(f + \mu)$. In a latency stage, the daily probability of surviving and progressing is $\delta(1 - \mu)$. The probability of remaining alive in that stage is $(1 - \delta)(1 - \mu)$. Summing over all possible waiting times gives the probability $s$ of surviving one stage and hence the overall activation probability

$$s = \frac{\delta(1 - \mu)}{1 - (1 - \delta)(1 - \mu)}, \qquad \Pr(\text{activation}) = s^m \frac{f}{f + \mu}.$$

Table S2 uses only hypnozoites that activated or died during follow-up. The first check followed 120 hosts and 240 mosquitoes for 365 days with a daily biting probability of 0.12 and otherwise default parameters (seed 2). The latency check followed a pulse of 300 imports with two latency stages and no onward transmission (seed 3). It was set to run for 1,500 days and ended on day 1,146, when no hypnozoites remained. The $\nu = 0$ check followed 80 hosts and 160 mosquitoes for 400 days with a daily biting probability of 0.10 (seed 1). The duration check started with 1,000 founder hosts, each carrying its own lineage, with $d = 2$ and no onward transmission (seed 6). It ended on day 14, when every clone had cleared.

#### S2.2 Recombination and clonal descent

Let $L$ be the haploid genome length in base pairs and $r$ the crossover rate per base pair. For two distinct products of a single outcrossed tetrad with unrelated parents, one of the three possible partners carries the same parental copy at any locus. Averaged over the six pairs, the expected fraction identical by descent (IBD) is therefore 1/3. Individual pairs can differ substantially.

A shared segment between two products ends at a chromosome boundary or a change in parental ancestry. Across 14 chromosomes, the expected mean segment length is $L/(14 + 2rL)$ for two products and $L/(14 + rL)$ for a product and its parent. Segments are counted without a minimum length threshold. The pairs are nested within oocysts. Both segment-length checks followed 120 hosts and 240 mosquitoes for 500 days with a daily biting probability of 0.14, starting with 20 infected hosts carrying 12 founder lineages (seed 7).

**Table S2. Verification of the reservoir and recorded ancestry**

| Quantity checked | Analytical expectation | Simulation result |
| --- | --- | --- |
| Activation without latency | $f/(f + \mu) = 72.2\%$ | 313 of 448 resolved (69.9%) |
| Activation after two stages | $s^2 f/(f + \mu) = 48.0\%$ | 438 of 874 resolved (50.1%) |
| No reservoir ($\nu = 0$) | No relapses | 0 relapses |
| Duration of patency | 2.00 days in the test setting | 2.02 days across 1,000 founder clones |
| IBD segment length, same oocyst | 0.49 Mb per segment | 0.48 Mb across 85 pairs from 45 oocysts |
| IBD segment length, parent and product | 0.76 Mb per segment | 0.78 Mb across 100 products |
| Relapse and its source hypnozoite | Genome-wide IBD = 1 | IBD = 1 for all 845 relapses |
| Distinct founder lineages | Genome-wide IBD = 0 | Maximum IBD = 0 across 28 pairs in each audit |

##### S2.3 Relapse origin and the parasite sampled previously

The three ancestry audits each followed 80 humans and 160 mosquitoes for 400 days, starting with eight founder lineages (seed 1). The first allowed one oocyst per uptake and one genotype per bite. The second allowed multiple oocysts, co-transmission and imports. The third included treatment, recrudescence and radical cure. Across these settings, respectively, 218, 362 and 265 relapsing clones were compared with their source hypnozoites.

A relapse inherits the genome of its source hypnozoite. Its relationship to a parasite sampled previously depends on which lineages were patent and sampled at that visit. The source comparison therefore checks that the simulator preserves ancestry. It does not impose a fixed level of relatedness between successive infections.

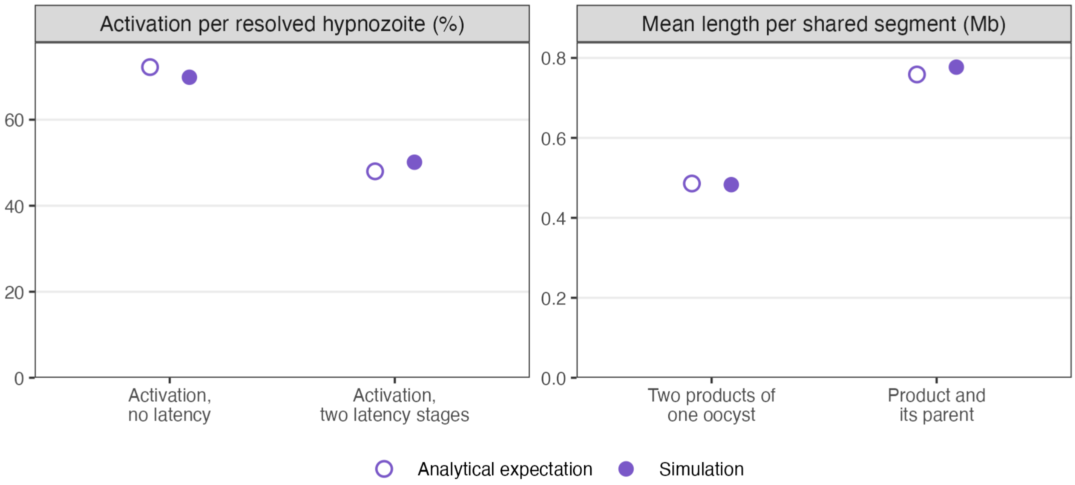

**Figure S1.** Verification of hypnozoite fate and recombination. Open circles show analytical expectations and filled points show the observed summaries from Table S2, side by side. The two panels have different units. Activation is measured per resolved hypnozoite and length per shared segment.

#### Supplementary Note S3. Example simulations, performance and reproducibility

##### S3.1 Infection histories and relatedness in a representative run

The representative simulation followed 200 humans and 400 mosquitoes for 1,095 days, starting with 40 infected hosts carrying 10 founder lineages. The daily biting probability was 0.08 per mosquito. Figure S2 shows a single realisation (seed 1). Across seeds 1–10, the mean acquisition rate over the second half of each run was 3.7 blood-stage clones per person-year, including 1.4 from new bites.

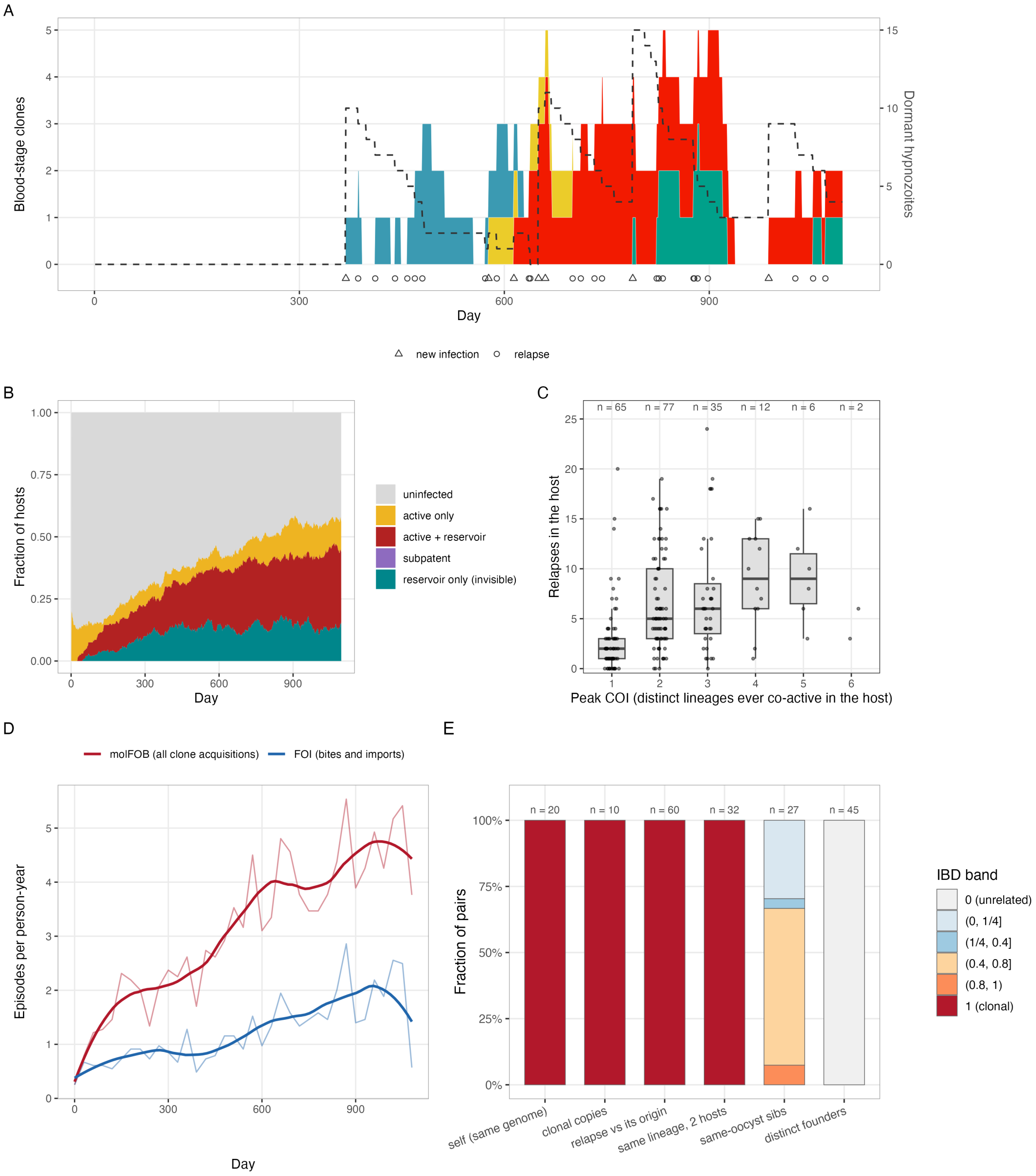

**Figure S2.** Infection dynamics and parasite relatedness for a single realisation (seed 1). (A) Blood-stage clones by lineage and hypnozoite burden (dashed line) in the host with the most relapses. Triangles mark new infections and circles mark relapses. (B) Proportion of hosts in each infection state, including those carrying only hypnozoites. (C) Relapses per infected host by peak complexity of infection (COI). (D) Molecular force of blood-stage infection (molFOB) and force of infection (FOI). (E) Genome-wide identity by descent (IBD) by genealogical relationship.

Reproduced from A representative run (malariafwd v0.1.0), generated with `dev/make-doc-figures.R`.

#### S3.2 Computational performance

Benchmarks were run on an Apple M5 laptop with 10 cores and 32 GB of RAM. The representative simulation followed 200 humans and 400 mosquitoes for three years (Section S3.1). Across ten seeds, the median number of parasite genomes was 1,560 per run, corresponding to approximately 1.2 million pairs for the genome-wide IBD analysis.

**Table S3. Simulation and pairwise IBD benchmarks for the representative scenario**

| Measurement | Median | Range across seeds |
| --- | --- | --- |
| Simulation wall-clock time | 7 s | 6–8 s |
| Peak memory of the SLiM process | 51 MB | 33–89 MB |
| Tree-sequence file size | 6 MB | 3–11 MB |
| Time to compute pairwise IBD | 0.7 s | 0.2–2.2 s |
| Peak memory of R and Python during IBD analysis | 420 MB | 340–640 MB |

Each row gives the median and the minimum and maximum across ten seeds. SLiM runs as a separate process. Its peak memory and the combined peak memory of R and Python during subsequent IBD analysis were measured separately. The tree-sequence file is one component of the total disk space shown in Figures S3 and S4.

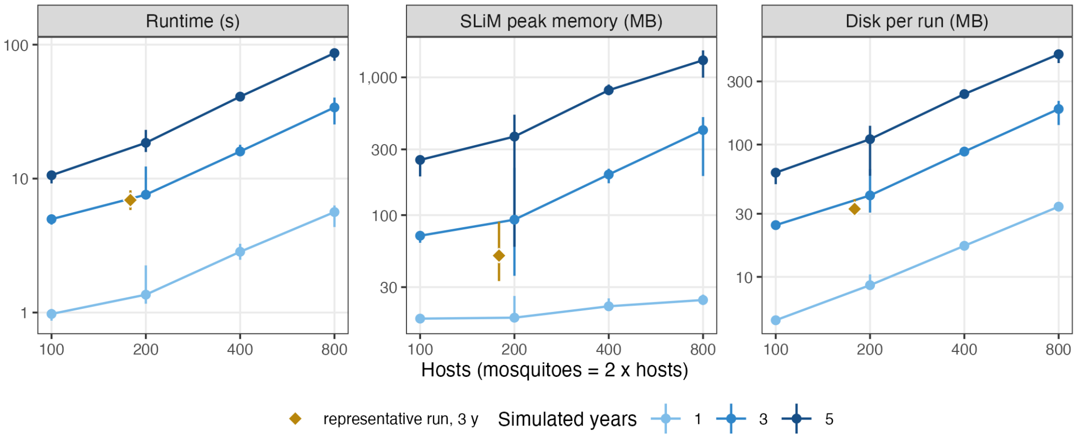

**Figure S3.** Computational scaling with population size and simulation duration. Each panel shows results for 100, 200, 400 and 800 human hosts, with two mosquitoes per host and the other parameters at their defaults (Table S1). Blue lines indicate simulations of one, three and five years. Points and vertical bars show the median and range (minimum to maximum) across three seeds per setting. Gold diamonds mark the representative three-year scenario with 200 hosts (Table S3), offset horizontally for visibility, and show the median and range across ten seeds. Both axes use logarithmic scales.

Runtime and peak SLiM memory increased with population size and simulation duration (Figure S3).

#### S3.3 Long-term simulations and retention of parasite genealogies

With the population fixed at 400 hosts, the absolute differences in peak memory between transmission settings were largest at 50 years (Figure S4). Figure S5 shows how the choice to retain complete genealogies affects both memory use and the scope for retrospective comparisons.

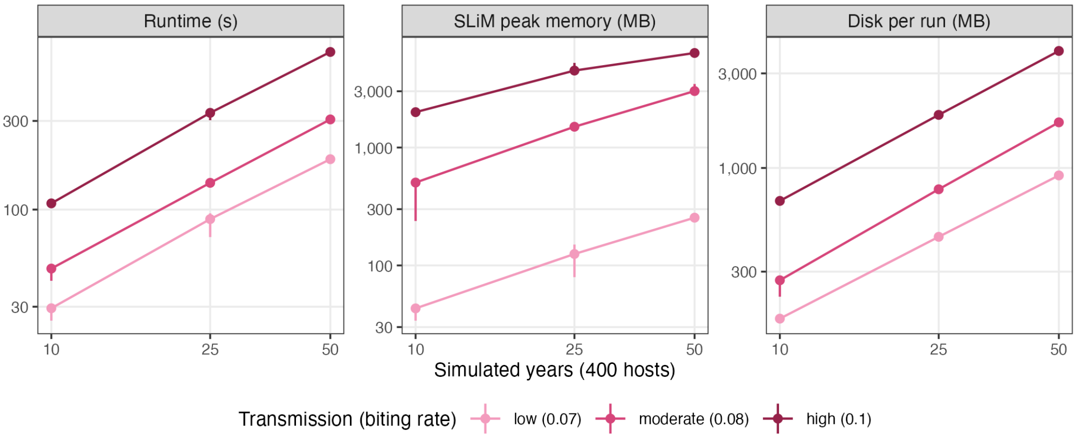

**Figure S4.** Performance over 10, 25 and 50 simulated years in 400 hosts. Low, moderate and high transmission settings correspond to daily biting probabilities per mosquito of 0.07, 0.08 and 0.10, with the other parameters as in the calibration scenario (Section S3.4). Both axes use logarithmic scales. Points and vertical bars show the median and range (minimum to maximum) across three seeds per setting.

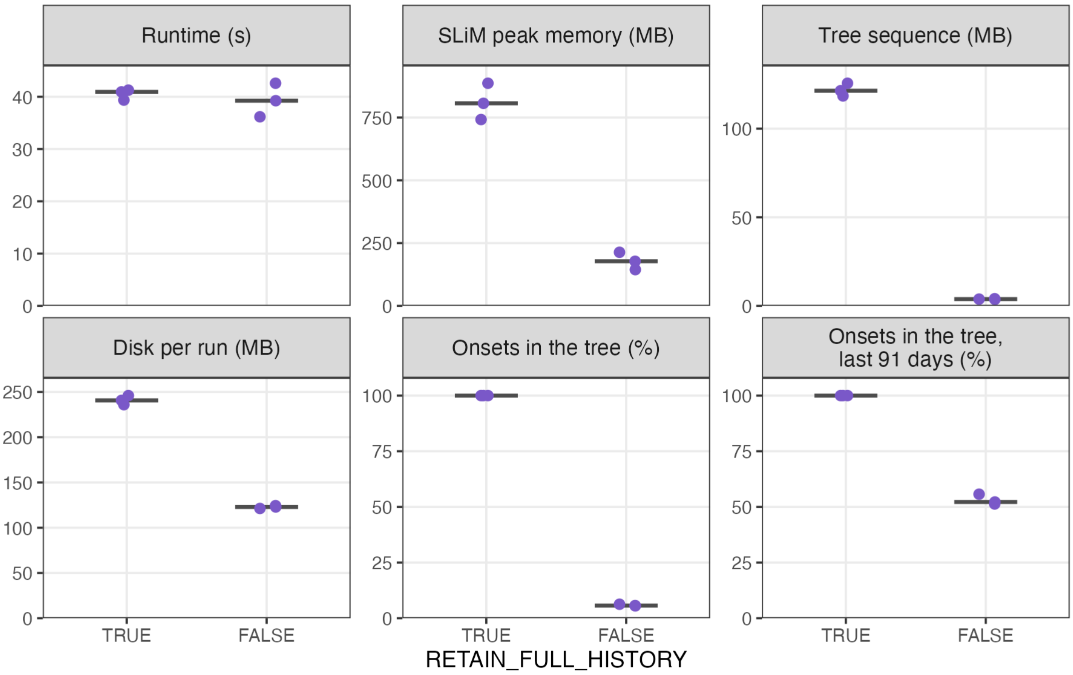

**Figure S5.** Retaining parasite genealogies in 400 hosts over five years, with the other parameters at their defaults. `RETAIN_FULL_HISTORY` is enabled by default. The lower middle and right panels show the percentage of blood-stage clone onsets retained in the final tree sequence over the full simulation and the last 91 days, respectively. Points show individual runs and horizontal bars show the median across three seeds per setting.

With full retention disabled, peak SLiM memory fell by about 80% and runtime changed little. Only about half of the onsets in the final 91 days remained in the tree sequence.

##### S3.4 Differential detection and masked relapses

To assess differential detection (Figure S6A), the representative scenario described in Section S3.1 was repeated with detection probabilities of 0.60 for primary infections and 0.15 for relapses. The analysis included relapse and local reinfection onsets after day 548. For each seed, the proportion of onsets attributable to relapse was calculated among all eligible onsets and among detected onsets.

The calibration scenario (Figure S6B) followed 400 humans and 800 mosquitoes for five years, with 20 initially infected hosts, 10 founder lineages, a daily biting probability of 0.08 and $\nu = 3$. Results are means over seeds 1–3 for the final three years. In each run, the two relapse fractions were calculated from the same event history with and without masked relapses.

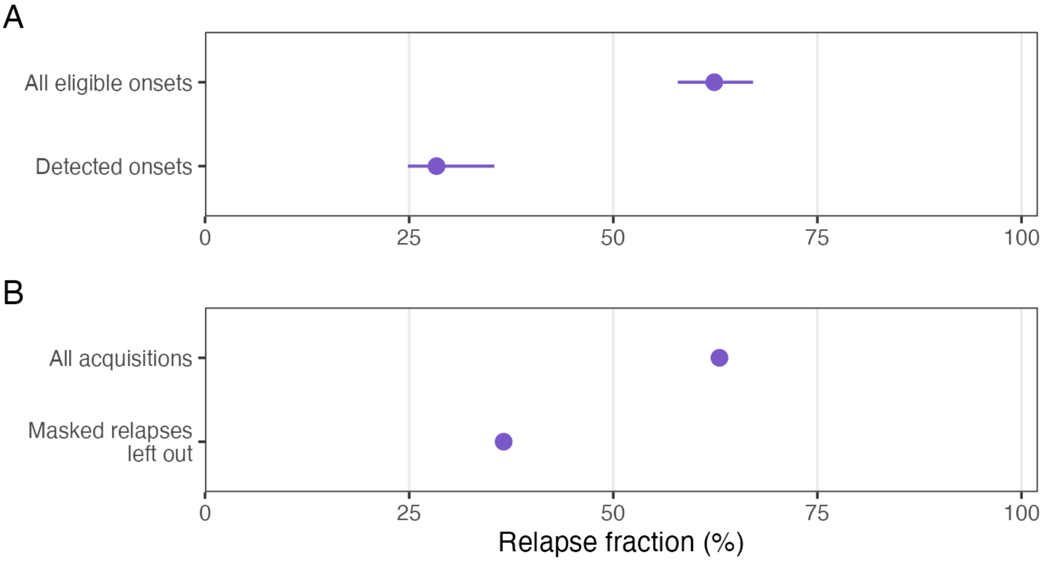

**Figure S6.** How observation changes the estimated contribution of relapses. (A) Mean relapse fractions among all eligible and detected clone onsets. Horizontal lines show the minimum and maximum across ten seeds. (B) Mean relapse fractions before and after excluding masked relapses. Horizontal lines show the minimum and maximum across three seeds. The two panels use separate simulations and different counting rules.

##### S3.5 Software and analysis files

The simulations use malariafwd v0.1.0, SLiM (version 5.2 or later) and R. Genealogical analyses use Python with tskit. The versioned source provides the simulation engine and R functions. The analysis scripts listed below use paths relative to the source repository. From the root of a local copy of the v0.1.0 source, the following R commands install the package and check the available software.

```
remotes::install_local(".", dependencies = TRUE, upgrade = "never")
library(malariafwd)
check_setup()
```

The validation suite documents the checks in Table S2. The reservoir and clearance tests are in `tests/testthat/test-run.R`. The following commands run these tests and the ancestry, parameter and recombination audits.

```
testthat::test_local(filter = "^run$")
source("inst/validation/audit_events_and_ibd.R")
source("inst/validation/check_parameters.R")
source("inst/validation/audit_arg_recombination.R")
source("inst/validation/audit_arg_junctions.R")
```

The representative run and calibration analysis supply the summaries in Figure S6. The following scripts generate the underlying summaries.

```
source("dev/make-doc-figures.R")
source("inst/validation/calibrate_nu.R")
source("dev/calibration-table.R")
```

Every table, quoted number and figure in this supplement is regenerated by the scripts in the analysis repository, which rerun the checks and analyses above against the installed v0.1.0 release. From the root of a copy of that repository, the following commands install v0.1.0 into a project library and run the scripts in order.

```
Rscript setup.R
Rscript run_all.R
```

Each script stops if a number it regenerates differs from the value reported here. From scratch, the scripts take about 2.5 hours on the laptop described in Section S3.2, almost all of it for the benchmarks. The repository's README lists the script and output file behind each table and figure. Figure S1 uses the first two and the two segment-length rows of Table S2. Figure S6A shows 62% (58–67%) and 28% (25–35%), and Figure S6B shows 63% (62–64%) and 37% (36–37%). Ranges describe variation across seeds.

#### References

S. Auburn, U. Böhme, S. Steinbiss, H. Trimarsanto, J. Hostetler, M. Sanders, Q. Gao, F. Nosten, C. I. Newbold, M. Berriman, R. N. Price, and T. D. Otto. A new *Plasmodium vivax* reference sequence with improved assembly of the subtelomeres reveals an abundance of *pir* genes. *Wellcome Open Research*, 1:4, 2016. doi: 10.12688/wellcomeopenres.9876.1.

A. Miles, Z. Iqbal, P. Vauterin, R. Pearson, S. Campino, M. Theron, K. Gould, D. Mead, E. Drury, J. O'Brien, V. Ruano Rubio, B. MacInnis, J. Mwangi, U. Samarakoon, L. Ranford-Cartwright, M. Ferdig, K. Hayton, X.-Z. Su, T. Wellems, et al. Indels, structural variation, and recombination drive genomic diversity in *Plasmodium falciparum*. *Genome Research*, 26 (9):1288–1299, 2016. doi: 10.1101/gr.203711.115.

M. T. White, S. Karl, K. E. Battle, S. I. Hay, I. Mueller, and A. C. Ghani. Modelling the contribution of the hypnozoite reservoir to *Plasmodium vivax* transmission. *eLife*, 3:e04692, 2014. doi: 10.7554/eLife.04692.
